# Evaluating genetic risk in individuals with a positive family history of celiac disease

**DOI:** 10.64898/2026.12.10.26370136

**Authors:** Jonathan Govrin, Talha Asif, Michele J. Alkalay, Peter H.R. Green, Ezra Burstein, Alexandre Bolze, Xiao-Fei Kong

## Abstract

First-degree relatives (FDRs) of individuals with celiac disease have an about tenfold increased risk of CeD. We investigated whether HLA-DQ risk stratification or a polygenic risk score (PRS) could enable more precise, personalized screening strategies. Using genomic data from the *All of Us* Research Program, we evaluated 3171 unaffected participants with a positive family history (FH^+^); 88.5% were FDRs of affected individuals, and 37.7% reported a sibling with a CeD diagnosis. FH^+^ unaffected participants showed a significant enrichment of the HLA-DQ2.5 haplotype. The CeD-specific PRS was significantly higher in FH^+^ unaffected relatives than in FH^-^ controls (2.69±2.05 vs. 2.00±1.81, *p*=2.59E-56). Furthermore, individuals with two or more affected family members have significantly higher PRS than those with only one. PRS correlated well with HLA-DQ genotype risk tiers; 7.3% of FDRs were at high risk, and 24.3% were at no risk. Our study paves the way for using genetic information to guide CeD screening in those with a positive family history.

## Introduction

Celiac disease (CeD) is a chronic small intestine disease affecting approximately 1% of people worldwide. It is triggered by dietary gluten and is more common in females^1-3^. Currently, the only treatment is lifelong adherence to a strict gluten-free diet, which can impose substantial nutritional, financial, social, and psychological burdens^4-6^. First-degree relatives (FDRs) of affected individuals have an approximately tenfold higher risk of developing CeD than the general population^7-9^. Several clinical guidelines recommend screening FDRs^10, 11^; however, screening rates remain low in this at-risk group ^12^, and recommendations vary regarding whether to screen asymptomatic individuals, the use of HLA-DQ testing, and the frequency of repeat screening ^10, 11^. These challenges raise an important question: Can genetic testing guide screening strategies for this population at increased risk for CeD?

Genetic susceptibility plays a central role in CeD development. Genome-wide association studies (GWAS) on CeD showed that variants near the HLA-*DQA1* and *DQB1* genes have the highest significance, while the association signal extends across the entire HLA region, from *HLA-A, -B*, -*C* to *HLA-DPA1* and *-DPB*^*13-17*^; the *HLA-DQB1*02:01* allele confers the highest risk for CeD. This allele is in strong linkage disequilibrium with *DQA1*05:01, DRB1*03:01*, and *B*08:01*, which together form the ancestry haplotype 8.1 (AH8.1) in European populations. HLA-DQ2.5 is an HLA-DQ α/β heterodimer encoded by *DQA1*05:01* and *DQB1*02:01* alleles, respectively^17, 18^. Clinically, the haplotype is commonly called HLA-DQ2.5 and is most frequent in CeD patients. Three other CeD-associated HLA-DQ haplotypes are DQ2.2, DQ7.5, and DQ8.1. Each individual carries two HLA-DQ haplotypes, one inherited from each parent, and the combination of these two haplotypes defines the HLA-DQ genotype. Considering these four CeD-associated haplotypes, together with haplotypes lacking these risk alleles (designated X), individuals can be classified into 15 possible HLA-DQ genotypes^19-22^.

The risk of developing CeD varies across HLA-DQ genotypes, and we can estimate the effect size of each of the fifteen and stratify them into four different categories. PRS for CeD integrate the effects of various genetic variants into a single measure of inherited susceptibility. Our data, together with others, showed that PRS provide a more accurate genetic risk assessment than simply determining whether an individual carries HLA-DQ2 or -DQ8^17-20, 22^. In this study, we test whether HLA-DQ risk stratification or PRS enables more precise risk assessment for at-risk individuals.

## Methods

### Study Design and Cohort

The *All of Us* Research Program, funded by the National Institutes of Health, has enrolled more than half a million participants and collected a wide range of data, including survey data, genomic data, electronic health records, and other health-related information^17, 23^. This project aims to represent the population of the United States, with particular emphasis on populations historically underrepresented in biomedical research^22^. We used survey data from the *All of Us* Curated Data Repository (C2024Q3R4) to identify study participants. We used the question “*Including yourself, who in your family has Celiac Disease? Select all that apply*.” in the survey to identify self-reported CeD status and family history. Of 6454 who reported positive CeD family history, 3588 had Whole-Genome Sequencing (WGS) data, including 417 (11.6%) CeD-positive (i.e., selected ‘Self’ to the above question) and 3171 CeD-negative individuals (S.Table 1). The latter group, comprising individuals with a positive family history (FH^+^) of CeD who had not been diagnosed with CeD, served as the primary group of interest for subsequent analyses. The control group included individuals with documented tissue transglutaminase IgA (tTG-IgA) levels ≤4 IU/mL, no CeD diagnosis in their EHRs or surveys, and no family history of CeD, yielding a final FH^−^ control group of 8,955 individuals.

**Table 1:** Demographic characteristics of All of Us participants with a positive family history of celiac disease.

|  | **FH+CeD-<br>(n=3171)** | **FH-CeD-<br>(n=8955)** | **FDR-adjusted<br>P value** |
|---|---|---|---|
| **Sex at birth** |  |  |  |
| Male | 881 (27.8%) | 2354 (26.3%) | NS |
| Female | 2290 (72.2%) | 6601 (73.7%) | - |
| **Age** |  |  |  |
| Mean ± SD | 54.3 ± 16.8 | 56.6 ± 17.0 | 1.22E-20 |
| 19-64 | 2121 (66.9%) | 5440 (60.7%) | 9.93E-10 |
| 65+ | 1050 (33.1%) | 3515 (39.3%) | - |
| **Race** |  |  |  |
| Asian | 26 (0.8%) | 197 (2.2%) | 9.92E-07 |
| Black or African American | 52 (1.6%) | 756 (8.4%) | 1.53E-39 |
| White | 2904 (91.6%) | 7492 (83.7%) | 8.73E-28 |
| **Ancestry** |  |  |  |
| Admixed American | 111 (3.5%) | 233 (2.6%) | 1.06E-02 |
| African | 72 (2.3%) | 862 (9.6%) | 2.00E-40 |
| European | 2954 (93.2%) | 7607 (84.9%) | 3.11E-32 |
| Other | 34 (1.1%) | 253 (2.8%) | 3.54E-08 |

FH+CeD-: Participants with a positive family history (FH<sup>+</sup>) of CeD who had not been diagnosed with CeD; FH-CeD-: Participants with documented tissue transglutaminase IgA (tTG-IgA) levels ≤4 IU/mL, no CeD diagnosis in their EHRs or surveys, and no family history of CeD. SD: Standard deviation; FDR: False discovery rate;  NS: Not Significant.

### HLA-DQ genotyping and polygenic risk score calculation

We extracted variants within the classical MHC region on chromosome 6 across a 5-megabase window (GRCh38: chromosome 6, 28.5-33.5 Mb) to generate region-specific binary PLINK files^24^. We then performed HLA typing using the HIBAG package as described previously^25^. The PRS considered HLA-DQ genotypes and 38 SNPs to generate individual risk scores, which we modified from a previous publication and already validated independently^17, 19^. Genetic ancestry predictions were computed by the *All of Us* Research Program with principal component data. We conducted all genomic processing using Hail (v0.2).

### Statistics

Statistical analyses were performed using the pandas and scipy libraries in Python. Categorical variables and HLA genotype distributions were analyzed using *X*^2^ contingency tests. Categories with fewer than 20 individuals in either cohort were collapsed into an “Other” category prior to statistical testing to comply with AoU Research Program data dissemination policies. P-values from categorical comparisons were adjusted within each analysis using the Benjamini-Hochberg False Discovery Rate procedure, with statistical significance defined as an adjusted *p*-value < 0.05. For continuous variables, we calculated means and standard deviations and used independent Welch’s t-tests to assess significance between cohorts. PRS analyses were considered hypothesis-driven and were therefore evaluated using unadjusted p-values, with statistical significance defined as *p* < 0.05.

## Results

### 1. Demographic and genetic ancestry analysis

To evaluate the genetic risks for CeD, we analyzed demographic and genetic ancestries in a total of 12,543 participants, divided into two groups: FH^+^CeD^-^ (n = 3171) and FH^-^CeD^-^ controls (n = 8955; Table 1). In the FH^+^CeD^-^ group, 88.5% were first-degree relatives of patients with CeD. Specifically, 37.7% reported having a sibling diagnosed with CeD, followed by mothers (22.6%), daughters (21.3%), grandparents (11.5%), sons (8.9%), and fathers (7.6%). Sex distribution was nearly identical between the two groups. FH^+^CeD^-^ were slightly younger on average than controls (54.3±16.8 vs. 56.5±17.0 years, *p* = 1.22E-20). For race and ancestry, FH^+^CeD^-^ were more likely to be White (91.6% vs. 83.7%, *p* = 8.73E--28) and of European genetic ancestry (93.2% vs. 84.9%, *p* = 3.11E-31). These results suggest that participants with non-European ancestry were more likely to be represented in the FH^-^CeD^-^ group than among those with a positive family history of CeD.

### 2. HLA-DQ genotype distribution

HLA-DQ genotypes were stratified into high-, moderate-, low-, and none-risk groups as previously reported^21^. FH^+^CeD^-^ individuals showed significant enrichment of high- and moderate-risk HLA-DQ genotypes compared with FH^-^CeD^-^ controls (Table 2). High-risk genotypes were markedly more frequent in FH^+^CeD^-^ group, including both DQ2.5/DQ2.5 (3.1% vs. 1.3%, *p* = 1.50E-10) and DQ2.5/DQ2.2 (4.2% vs. 2.9%, *p* = 8.30E-12). Interestingly, only three moderate-risk genotypes were significantly higher among the FH^+^CeD^-^ group, including DQ2.5/X, DQ2.5/8.1, and DQ2.5/DQ7.5, all three are DQ2.5 heterozygous. No significant difference was found for homozygous or heterozygous DQ8.1 genotypes or DQ2.2/7.5. We observed similar patterns when we considered only individuals of European ancestry (Table 2). Furthermore, more FH^-^CeD^-^ controls carried one or two copies of DQ2.2 or DQ7.5. Together, these findings indicated that increased CeD risk in unaffected relatives is mainly mediated by DQ2.5, with less contribution from other genotypes. 24.3% of participants in the FH^+^CeD^-^ group have no genetic risk (X/X) and should be excluded from CeD screening.

**Table 2:** Distribution of HLA-DQ genotypes in individuals with a positive family history of celiac disease.

| **HLA-DQ genotype** | **All ancestries** |  |  | **European ancestry** |  |  |
|  | **FH+CeD-<br>(n = 3,171)** | **FH−CeD-<br>(n = 8,955)** | **FDR-adjusted P value** | **FH+CeD-<br>(n = 2,954)** | **FH−CeD-<br>(n = 7,607)** | **FDR-adjusted P value** |
|---|---|---|---|---|---|---|
| **High** |  |  |  |  |  |  |
| DQ2.5/DQ2.5 | 98 (3.1%) | 115 (1.3%) | 1.50E-10 | 93 (3.1%) | 105 (1.4%) | 2.62E-08 |
| DQ2.2/DQ2.5 | 132 (4.2%) | 169 (2.9%) | 8.30E-12 | 126 (4.3%) | 152 (2.0%) | 1.12E-09 |
| **Moderate** |  |  |  |  |  |  |
| DQ2.5/X | 636 (20.0%) | 1113 (12.4%) | 6.20E-25 | 612 (20.7%) | 987 (13.0%) | 1.31E-21 |
| DQ2.5/DQ8.1 | 118 (3.7%) | 213 (2.4%) | 1.70E-04 | 112 (3.8%) | 189 (2.5%) | 0.003 |
| DQ2.5/DQ7.5 | 127 (4.0%) | 239 (2.7%) | 3.70E-04 | 120 (4.1%) | 213 (2.8%) | 0.007 |
| DQ2.2/DQ7.5 | 90 (2.8%) | 220 (2.5%) | NS | 83 (2.8%) | 181 (2.4%) | NS |
| DQ8.1/DQ8.1 | 32 (1.0%) | 97 (1.1%) | NS | 27 (0.9%) | 88 (1.2%) | NS |
| **Low** |  |  |  |  |  |  |
| DQ8.1/X | 323 (10.2%) | 956 (10.7%) | NS | 302 (10.2%) | 852 (11.2%) | NS |
| DQ7.5/X | 307 (9.7%) | 1333 (13.9%) | 9.00E-13 | 278 (9.4%) | 1134 (14.9%) | 2.62E-12 |
| DQ2.2/X | 302 (9.5%) | 1000 (11.2%) | 0.02 | 278 (9.4%) | 835 (11.0%) | NS |
| DQ2.2/DQ2.2 | 44 (1.4%) | 87 (1.0%) | NS | 42 (1.4%) | 69 (0.9%) | NS |
| DQ7.5/DQ8.1 | 66 (2.1%) | 200 (2.2%) | NS | 63 (2.1%) | 179 (2.4%) | NS |
| DQ7.5/DQ7.5 | 43 (1.4%) | 182 (2.0%) | 0.03 | 41 (1.4%) | 160 (2.1%) | NS |
| DQ2.2/DQ8.1 | 84 (2.6%) | 153 (1.7%) | 0.002 | 79 (2.7%) | 69 (0.9%) | 0.03 |
| **None** |  |  |  |  |  |  |
| X/X | 769 (24.3%) | 2878 (32.1%) | 4.80E-16 | 698 (23.6%) | 2326 (30.6%) | 2.34E-11 |

FH+CeD-: Participants with a positive family history (FH<sup>+</sup>) of CeD who had not been diagnosed with CeD; FH-CeD-: Participants with documented tissue transglutaminase IgA (tTG-IgA) levels ≤4 IU/mL, no CeD diagnosis in their EHRs or surveys, and no family history of CeD. NS: Not Significant.

### 3. Polygenic risk score in FH^+^CeD^-^ individuals

Our earlier studies demonstrated a significant difference in PRS between individuals of different genetic ancestry^17^; we then evaluated PRS distributions among participants of European predicted genetic ancestry across three groups (FH^-^CeD^-^, FH^+^CeD^-^, FH^+^CeD^+^,Figure 1). The FH^+^CeD^-^ cohort (n=2954) had a significantly higher mean PRS than the FH^-^CeD^-^ control cohort (n=7607) (2.69±2.05 vs. 2.00±1.81, *p* = 1.2E-81). Those with self-reported CeD with positive family history (FH^+^CeD^+^ cohort, n=388) had the highest PRS in three groups. PRS correlated well with HLA-DQ genotype-based risk stratification, FH^+^CeD^-^ individuals with high-risk tier have the highest PRS score, where those with low or none HLA-DQ risk tiers have a significantly lower PRS (Figure 1B).

**Figure 1:**
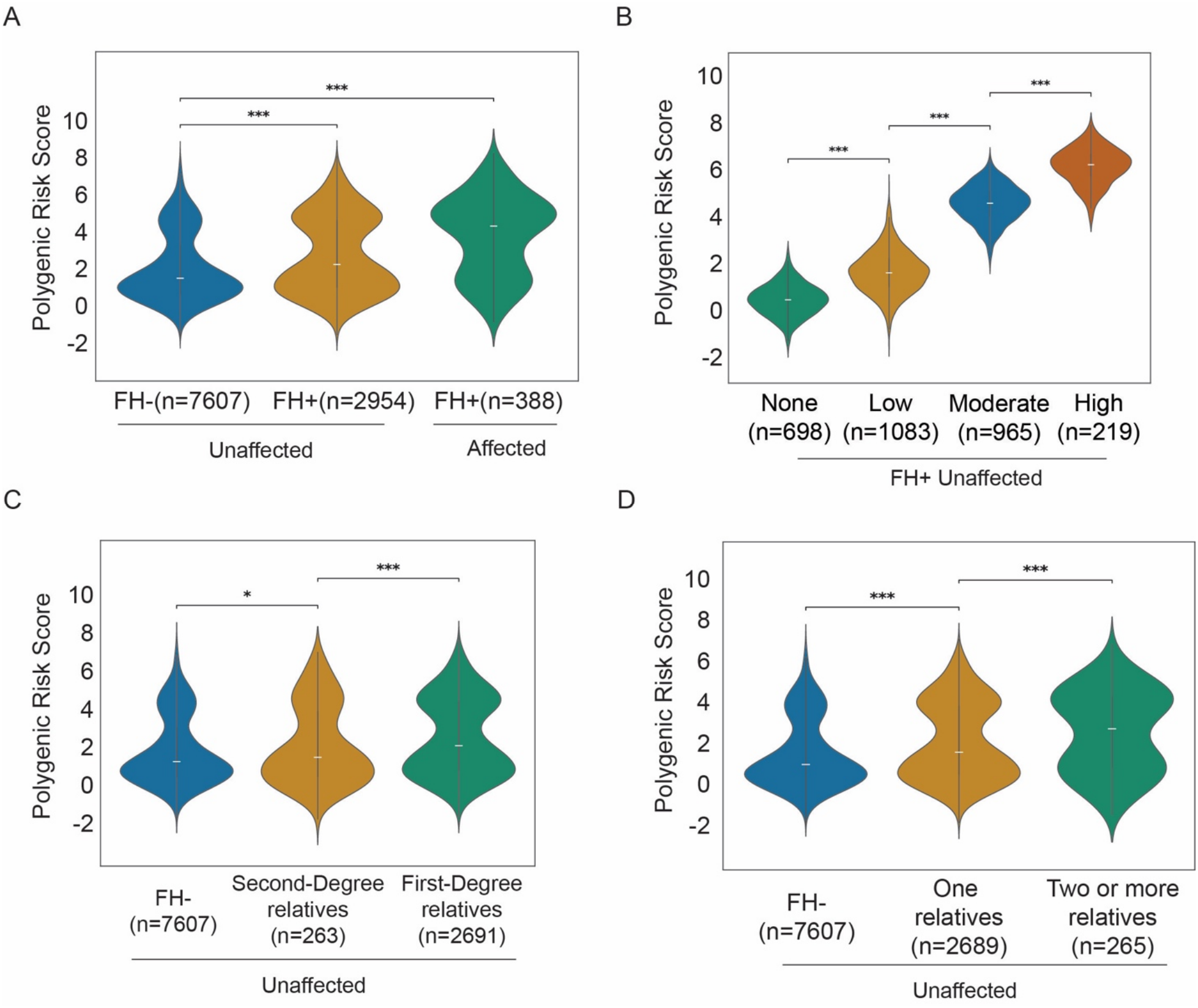
Elevated CeD polygenic risk scores in unaffected individuals with a positive family history. (A) Comparison of PRS among family history–negative controls, FH+ unaffected individuals, and FH+ affected individuals. (B) PRS among FH+ unaffected individuals stratified by HLA-DQ risk tiers. (C) PRS comparison between first- and second-degree relatives. (D) PRS comparison between individuals with one versus two or more affected relatives. P < 0.05; **P < 0.001.

### 4. The impact of the degree and number of affected relatives

In the FH^+^CeD^-^ group, 91.1% (n=2889) reported only a single affected relative, while very few reported two (8.2%, n=261) or three or more (0.7%, n=21) (S. Table 1). In contrast, individuals with self-reported CeD carried a significantly higher familial burden: 22.5% (n=94) reported two affected (*p* = 9.26E-19), while only 69.1% (n=288) reported one affected family member (*p* = 2.88E-38). Furthermore, in the FH^+^CeD^-^ cohort, mean PRS increased with the number of affected family members (Figure 1C). Between none (FH^-^CeD^-^) and one affected family member (n=2689), PRS was significantly higher in the one affected group (2.00±1.81 vs. 2.65±2.03, *p* = 1.00E-46). Furthermore, between one and two or more (n=265), PRS was significantly higher in the two-or-more group (2.65±2.03 vs. 3.14±2.14, *p* = 3.54E-04). In addition, we also found that those with first-degree relatives have a significantly higher PRS than those reporting second-degree relatives (Figure 1D).

## Discussion

It is established that first-degree relatives of individuals with CeD experience a substantially elevated risk of disease compared with the general population, prompting the current clinical recommendations for periodic screening ^10, 11^. This study, along with others, showed that PRS or HLA-DQ genotyping can improve risk stratification in at-risk individuals ^13, 19^-^21, 26, 27^. Our findings concluded that unaffected relatives with positive family history have a significantly higher PRS than FH-negative controls. Furthermore, within the unaffected cohort, PRS increased with more affected relatives. Examining the genetic architecture of the at-risk cohort, our data revealed that risk enrichment in is primarily driven by increased frequency of DQ2.5. From a clinical perspective, these findings carry implications for current screening approaches. Some guidelines recommend routine serologic testing for all first-degree relatives, despite differences in risk from patient to patient ^28^. Incorporating PRS into familial risk assessment can help bridge this gap by refining risk stratification, as our data indicated that positive DQ2.5 is the key driver of increased risk for CeD. Clinicians can leverage affordable, one-time genetic profiling to identify high-risk relatives who require more regular serologic surveillance, while low- or no-risk relatives require far less testing, sparing them the accompanying burdens. Furthermore, targeted surveillance of high-risk relatives could facilitate earlier diagnoses, mitigating long-term morbidities such as nutritional deficiencies and osteoporosis.

In this log-additive PRS model, the effect size (β) was derived from the log odds ratio (OR) associated with each HLA-DQ genotype^19, 20^. Individuals who did not carry any of the four CeD-associated HLA-DQ haplotypes (X/X) were used as the reference group. However, because CeD rarely occurs in individuals without a compatible HLA-DQ genotype, the number of CeD cases in the X/X reference group was limited, resulting in less precise OR estimates. An alternative approach is to use logistic regression to estimate the effect of each HLA-DQ genotype while adjusting for other covariates ^22^. For each genotype, a binary dummy variable was created, with individuals carrying the specified HLA-DQ genotype coded as 1 and all individuals without that genotype coded as 0. The resulting OR therefore represents the CeD risk associated with a given HLA-DQ genotype compared with all other genotypes combined, rather than with X/X alone. Consequently, these ORs differ substantially from those calculated using X/X as the reference group. Nevertheless, the ORs from the two approaches should be correlated. Several PRS models for CeD have been published, with reported areas under the receiver operating characteristic curve (AUCs) exceeding 0.8, supporting the potential utility of genetic risk models for CeD risk prediction^13, 19, 20, 26, 27, 29^. Although CeD PRS models can be further refined, our findings demonstrate that risk stratification based on HLA-DQ genotypes correlates well with PRS-based risk stratification. Our results, along with others, concluded that HLA-DQ genotype-based classification can serve as a practical surrogate for genetic risk stratification and complement existing approaches to CeD diagnosis^20-22^. For instance, the diagnosis of CeD in individuals with low-risk HLA-DQ genotypes should be made with caution, a scenario that we frequently encounter in clinical practice. Clinicians should carefully assess the magnitude of abnormalities in CeD-specific serologic markers, including tTG-IgA, DGP-IgA, and DGP-IgG, distinguishing clearly elevated values from those only slightly above the reference range. Histologic findings should also be interpreted carefully, particularly by distinguishing villous atrophy from isolated increases in intraepithelial lymphocytes, which are relatively common and less specific for CeD. Future studies are needed to determine whether this approach can improve the accuracy of CeD diagnosis.

Despite these promising insights, several limitations warrant consideration. Family history was self-reported, introducing the possibility of disease misclassification and recall biases. The FH^-^control cohort may also include selection bias, as it includes only those with available tTG-IgA testing, which may not represent the overall population. Finally, our PRS analyses were restricted to participants of European ancestry due to current limitations in PRS performance across non-European ancestral populations. Future research must prioritize prospective cohorts with FDRs of clinically confirmed index cases, evaluate the real-world clinical utility and cost-effectiveness of PRS implementation, and validate their utility in CeD prevention, such as GFD in those with high-risk genotypes or rotavirus vaccination^30^.

## Data Availability

The data and code used in this study are available as a shared workspace to registered researchers of the All of Us Researcher Workbench.

https://www.researchallofus.org/

